# Decidual limnal cells are a ubiquitous un(der)recognized, endometrial epithelial-derived cell with a role in placental separation at delivery

**DOI:** 10.64898/2026.12.15.26370567

**Authors:** Teresa Chou, Lisa M. Rogers, Siddhesh Thakur, Spyridon Bakas, Pamela L. Shaw, Elisheva Shanes, Lee A. D. Cooper, David M. Aronoff, Jeffery A. Goldstein

## Abstract

**Introduction:** The placenta supports fetal development and receives 20% of cardiac output at term. After delivery of the fetus, the placenta rapidly separates, and appropriate timing of separation is critical. Early separation – abruption – threatens the fetus and pregnant patient. Late separation – retained placenta – is associated with infection and hemorrhage. We identify a modified endometrial epithelial cell present in placental membranes that we newly term “limnal cells”. We propose the placental zone of separation as a plexus of limned glands and blood vessels in the decidua. Finally, we provide evidence for an association of limned delivered membranes with adverse delivery and postpartum outcomes.

**Methods:** Procedures were approved under IRB STU00225072. Visium-HD spatial transcriptomics (ST) data of eight placental membrane cases co-registered with high resolution hematoxylin-and-eosin-stained scans were processed with Seurat. Limnal cells were identified in a single-cell (SC) dataset of 3^rd^ trimester placental membranes (GEO: GSE282837) and integrated with an SC dataset of 1^st^ trimester placental disc (E-MTAB-6701). DESEQ2 and Enrichr were used for differential gene expression and pathway analysis. Immunohistochemistry (IHC) was performed for pan-keratin, SLC34A2, and PAX-8 on placental membrane and gravid hysterectomy specimens with membranes *in situ*. Placental membrane whole-slide images from 2,344 placentas underwent machine learning (ML) patch classification to identify areas with and without limnal cells. Proportion limned was calculated from total limned and unlimned patches. Association with adverse delivery outcomes was tested using ordinary least squares linear regression or logistic regression.

**Results:** ST analysis identified a cell cluster expressing endometrial epithelial cell markers that mapped to morphologically distinct, attenuated cells along the basal aspect of the placental membranes, which we term limnal cells. Integrated SC analysis found that limnal cells show a distinct transcriptome with enriched cell shape and adhesion pathways relative to 1st trimester endometrial epithelium. On IHC, these cells express SLC34A2, cytokeratin 8/18, and PAX8. In the gravid uterus with membranes *in situ*, IHC identifies a plexus of SLC34A2+ limned glands and CD34+ blood vessels, which may define the placental separation zone. ML patch classification revealed the presence of limned decidua in all examined placental membrane slides. Decreases in proportion limned was associated with abnormally adherent placenta, estimated blood loss, hemoglobin decrement, and abruption.

**Conclusion:** We describe decidual limnal cells as a population of endometrial epithelium with distinct transcription, localization, morphology, and function. Based on the presence of a limned glandular and vascular plexus in the decidua of the gravid uterus, we propose their role as deliberate break points in the placental separation zone, akin to tearable perforations in a notebook. Lower proportions of limned decidua correlate with postpartum hemorrhage, hemoglobin drop, and abnormally adherent placenta.

## INTRODUCTION

The placenta is the temporary organ that forms during gestation and takes on functions of nutrient uptake, waste disposal, hormone secretion, immune tolerance, and physical barrier while the fetal organs develop.^1^ After delivery of the fetus, the placenta is rapidly delivered.^2^ This is a high-stakes event where timing is critical. Premature placental separation results in abruption.^3,4^ Conversely, delayed or incomplete separation represents retained placenta, which carries risk of infection, hemorrhage, or need for hysterectomy.^5,6^ Complications after placental separation, including loss of uterine tone, may lead to postpartum hemorrhage.^7,8^ Abruption, retained placenta, and postpartum hemorrhage are leading contributors to severe maternal morbidity and mortality.^9–11^

The normal plane of separation between the placenta and uterus is through the decidua — the endometrial lining under the influence of progesterone — although the separation zone is not thought to be identifiable prior to delivery.^6,12,13^ Current theories of placental separation suggest that after delivery, the contracting uterine myometrium generates a shearing force through the decidual stroma, likely weakened by changes in collagen structure and edema, ultimately expelling the placenta.^14,15^

The endometrial epithelium plays a key role in implantation and early pregnancy. Model organisms lacking endometrial glands are sterile.^16,17^ Across the menstrual cycle, hormone signaling drives endometrial proliferation, followed by differentiation from cuboidal to columnar morphology and accumulation of secretory vacuoles.^18^ If successful implantation occurs, this secretory gland morphology is thought to facilitate histiotrophic nutrition in early pregnancy, referred to as “uterine milk”, to support the developing embryo before maternal blood supply is established.^1,19,20^ However, a role for endometrial glands after the 2nd trimester has not been described. In late gestation, glands are thought to degenerate or disappear from the decidua basalis.^21^ In modern descriptions of the placental membranes at term, endometrial glands are not mentioned,^22^ or mentioned as mimics for maternal vessels,^23^ or as mimics of endometrial dysplasia (the Arias-Stella reaction).^1,24^

The goal of this work is to describe an endometrial epithelial cell in the placental membrane, which we newly term “limnal cells,” rooted in the verb “limn” (to outline or delineate), with unique morphologic and transcriptional features, and to propose a function in placental separation at delivery.

## METHODS

### Patients, ethics

This work was approved by the institutional review board as STU00225072. Patient information was retrieved from the institutional electronic data warehouse. Slides and formalin-fixed, paraffin-embedded tissue blocks were retrieved from the archival storage. Gestational age (GA) at delivery, delivery route, estimated blood loss, hemoglobin levels, delivery notes, and placental pathology reports were extracted from the delivery record. Hemoglobin drop was measured as highest hemoglobin level within 24 hours prior to delivery minus lowest hemoglobin level within 24 hours after delivery. Delivery reports were hand-parsed for evidence that the placenta showed delayed delivery greater than 30 minutes, was manually removed, removed by curettage, was delivered in pieces, or there was evidence of retained placenta on imaging or manual sweep. Fragmented placenta was defined by placental pathology reports with a final diagnosis describing the placenta as fragmented or disrupted or when a weight is not reported. Placental pathology reports were automatically parsed as described for diagnosis of retroplacental hematoma.^25^

### Spatial and single-cell transcriptomics

This was a study of group B *Streptococcus* (GBS) infection in placental membranes using 4 infected cases and 4 control cases matched on GA but without maternal acute inflammatory response. Spatial sequencing was performed using the Visium-HD platform (10X Genomics). Prior to transcriptomics, slides were hematoxylin and eosin (H&E) stained and digitized using a Leica GT450 scanner at 40x magnification (0.26 microns per pixel). Nuclei were identified using CellVIT++,^26^ and transcripts assigned using SpaceRanger and Seurat. Results in the present study do not differ based on GBS status. Limnal cells were identified in a single-cell (SC) dataset of 3^rd^ trimester placental membrane (GEO: GSE282837) using Seurat label transfer, then integrated using Harmony with an SC dataset of 1^st^ trimester placental disc (E-MTAB-6701).^27–29^ DESEQ2 was used for differential gene expression (Log_2_FC>1, p<0.05). EnrichR was used for pathway enrichment analysis compared to background gene expression (GO Cellular Component and Biological Process, FDR<0.05).^30^

### Gravid hysterectomy

To assess the placental separation zone *in utero*, we retrieved gravid hysterectomy slides from clinical archives. Though procedures were typically performed for suspected placenta accreta spectrum, findings were similar in cases where hysterectomy was performed for tumor or investigation of unexplained maternal death.

### Immunohistochemistry (IHC)

Staining was performed at the Northwestern University Robert H. Lurie Cancer Center Pathology Core IHC lab CD34 and SLC34A2 (D6W2G clone, Cell Signaling Technology, Danvers MA). PAX-8 and cytokeratin 8/18 (Cam5.2 clone) immunohistochemistry were performed by the Northwestern Memorial Hospital clinical lab using validated protocols.

### Machine learning, region classification

We digitized H&E-stained slides of placental membrane at 40X magnification using a Leica GT450 (0.26µ per pixel). Inclusion criteria include spontaneous vaginal delivery at ≥ 28 weeks gestation. A description of the cohort is provided in **Supplemental Table 1**. We developed a machine learning classifier to identify limned basal membrane regions. For patch extraction, foreground tissue was identified using Otsu’s method.^31^ 256x256 pixel non-overlapping patches were extracted from the tissue area. Image features were extracted using the EfficientNetV2s feature extractor.^32^ Patches were classified as limned basal membrane, unlimned basal membrane – sections of basal membrane without limnal cells, glass – empty patches, blood, or one of 11 common tissue types or findings: amnion; decidua (non-basal), decidual necrosis, extravillous trophoblast (EVT), fibrous-EVT interface, fibrous, maternal inflammatory response (MIR), stage 1; MIR-2, MIR-3, necrosis/debris, or entrapped villous tissue from the disc. Patch classification used two fully connected layers of 256 and 64 neurons with relu activation followed by a final classification layer with softmax output. During training, image augmentation using random flips, random hue (max_delta = 0.1), random contrast (0.9-1.1) and random brightness (0.1) were used. Additionally, dropout of 20% of features was used prior to the first fully connected layer. Training used categorical crossentropy loss with an initial learning rate of 1e-4 with reduced learning rate by 0.5 after 3 epochs of plateau and up to 100 epochs of training with early stopping after 10 epochs of plateau. Model performance was measured in a validation set of 20% of patients for which patches were held out. A description of the model performance in the validation data is shown in **Supplemental Table 2**.

**Table 1.**
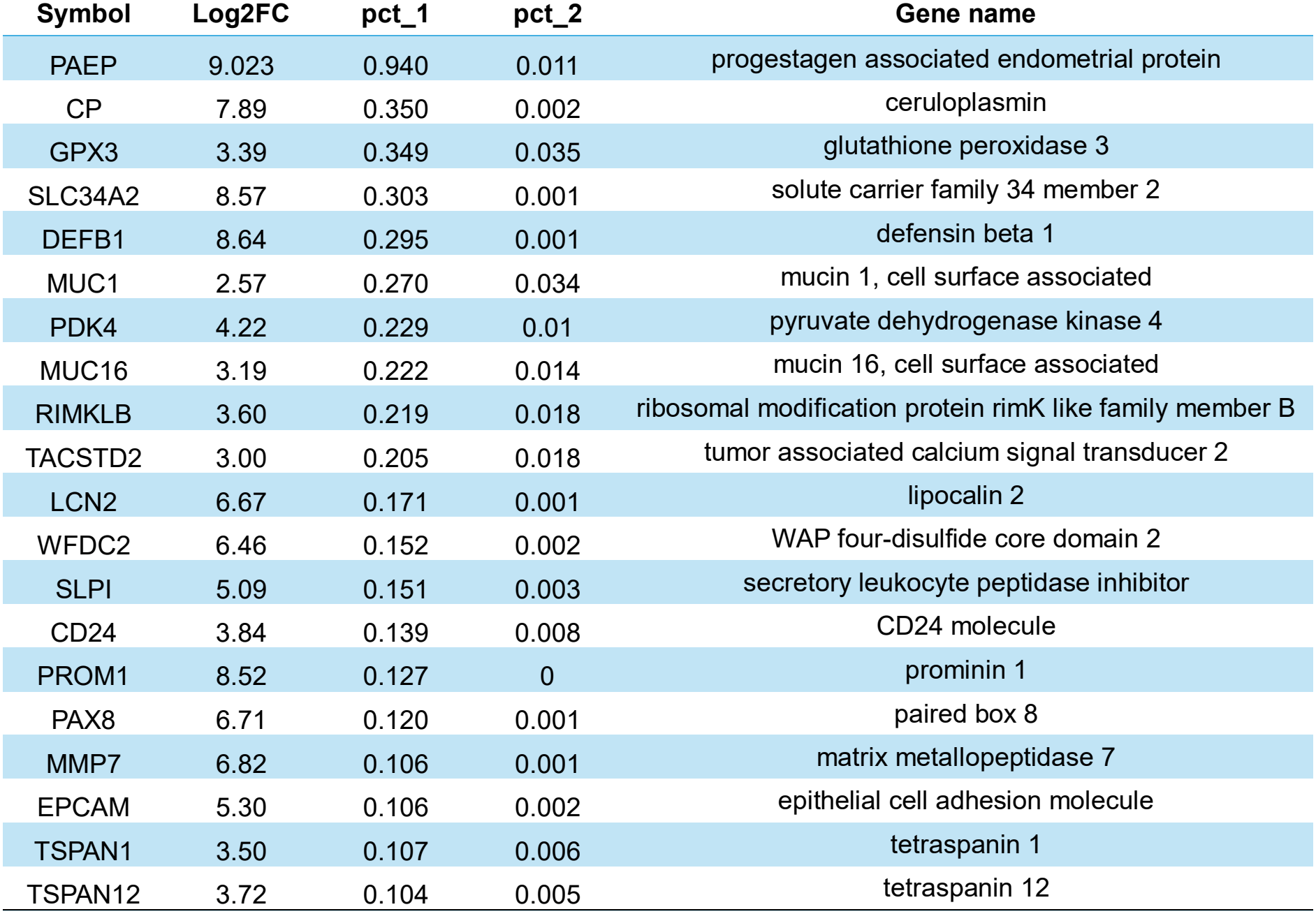
Differentially expressed genes (DEG) in limnal cells. All DEG have an adjusted p-value of 0.

| **Symbol** | **Log2FC** | **pct_1** | **pct_2** | **Gene name** |
|---|---|---|---|---|
| PAEP | 9.023 | 0.940 | 0.011 | progestagen associated endometrial protein |
| CP | 7.89 | 0.350 | 0.002 | ceruloplasmin |
| GPX3 | 3.39 | 0.349 | 0.035 | glutathione peroxidase 3 |
| SLC34A2 | 8.57 | 0.303 | 0.001 | solute carrier family 34 member 2 |
| DEFB1 | 8.64 | 0.295 | 0.001 | defensin beta 1 |
| MUC1 | 2.57 | 0.270 | 0.034 | mucin 1, cell surface associated |
| PDK4 | 4.22 | 0.229 | 0.01 | pyruvate dehydrogenase kinase 4 |
| MUC16 | 3.19 | 0.222 | 0.014 | mucin 16, cell surface associated |
| RIMKLB | 3.60 | 0.219 | 0.018 | ribosomal modification protein rimK like family member B |
| TACSTD2 | 3.00 | 0.205 | 0.018 | tumor associated calcium signal transducer 2 |
| LCN2 | 6.67 | 0.171 | 0.001 | lipocalin 2 |
| WFDC2 | 6.46 | 0.152 | 0.002 | WAP four-disulfide core domain 2 |
| SLPI | 5.09 | 0.151 | 0.003 | secretory leukocyte peptidase inhibitor |
| CD24 | 3.84 | 0.139 | 0.008 | CD24 molecule |
| PROM1 | 8.52 | 0.127 | 0 | prominin 1 |
| PAX8 | 6.71 | 0.120 | 0.001 | paired box 8 |
| MMP7 | 6.82 | 0.106 | 0.001 | matrix metallopeptidase 7 |
| EPCAM | 5.30 | 0.106 | 0.002 | epithelial cell adhesion molecule |
| TSPAN1 | 3.50 | 0.107 | 0.006 | tetraspanin 1 |
| TSPAN12 | 3.72 | 0.104 | 0.005 | tetraspanin 12 |

**Table 2.** Association of proportion limned with adverse pregnancy outcomes. For EBL and hemoglobin drop, values are mean ± standard deviation and linear regression is used. For retroplacental hematoma, retained placenta, and fragmented placenta, the number of cases with the diagnosis present is shown and logistic regression is used.

| Outcome | n | values | Diagnosis present | coefficient | standard error | p |
|---|---|---|---|---|---|---|
| EBL | 2340 | 311+/-253 |  | -200 | 62.7 | 0.0015 |
| Hemoglobin drop | 593 | 1.96+/-1.49 |  | -2.6 | 0.72 | 0.0003 |
| Retroplacental hematoma | 2344 |  | 112 | -3.14 | 1.28 | 0.0143 |
| Retained placenta | 1550 |  | 187 | -2.04 | 1.02 | 0.0467 |
| Fragmented placenta | 2337 |  | 200 | -2.46 | 0.96 | 0.0106 |

### Analysis of limned proportions, hemorrhage, adherence

For each section of membrane roll we counted the total number of limned basal membrane patches. Because slides contain different amounts of tissue, we calculated the limned proportion, defined as:

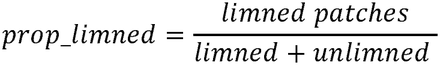

We excluded cases with twins or higher order gestation, procedures intended to terminate the pregnancy, cesarean section, operative vaginal deliveries, and delivering before 16 weeks. We excluded slides with fewer than 20 patches each of decidua, EVT, and fibrous-EVT border. For cases with multiple slides, the patch counts were summed across slides, then the proportion limned was calculated. We tested the association of proportion limned with adverse pregnancy outcomes using statsmodels (version 0.14.5) with GA as a covariate. Ordinary least squares regression was used for estimated blood loss (EBL) and hemoglobin drop; logistic regression was used for retroplacental hematoma, retained placenta, and fragmented placenta using ordinary least squares regression with GA as a covariate. Retroplacental groups were compared using student’s t-test or Mann-Whitney U tests in scipy or logistic regression in statsmodel.

### Literature searches

Searches for biomedical journal literature were performed in PubMed MEDLINE and Web of Science from October 30, 2025 to April 5, 2026. An additional search was performed June 20, 2026. Search terms were tested and either rejected or used based on communication with the authors. Search terms included: decidua*, (zona OR stratum), (compactum OR compacta), uterus, uterine, placenta*, endometri*. Terms for pregnancy, delivery or birth were added in subsequent searches to remove results describing tissues during the menstrual cycle. In the search conducted in June of 2026, the terms (separation AND zone) were added. Literature retrieved using these terms was sparse, and most of the literature described these tissues in livestock and other non-human mammals. When limited to humans, results were minimal and most predated 1990 publication dates. Searches of the university’s online textbook collection were conducted using similar terms. Using the terms from the biomedical literature search, structured Google searches were performed to retrieve white or gray literature such as lecture materials, presentations, conference presentations and general online resources. These searches retrieved resources describing the structural architecture of the endometrium and uterine / endometrium changes under normal and pathological pregnancy and delivery conditions. To retrieve genes identified as elevated or enriched in the endometrium, the Human Protein Atlas was consulted.

## RESULTS

### The membranous decidua is limned by a distinct cell type

We identified a cluster of cells characterized by a distinct transcriptional profile that are present on the basal aspect of the placental membranes and show thin, elongated cell bodies and nuclei (**Figure 1**). Review of marker genes relative to other PM cells is consistent with endometrial epithelial origin (**Table 1, Supplementary Table 1**). We coin the term “decidual limnal cells,” inspired by the verb “limn” (to outline or delineate), to describe the attenuated endometrial epithelial cells that outline the basal decidua.

**Figure 1.**
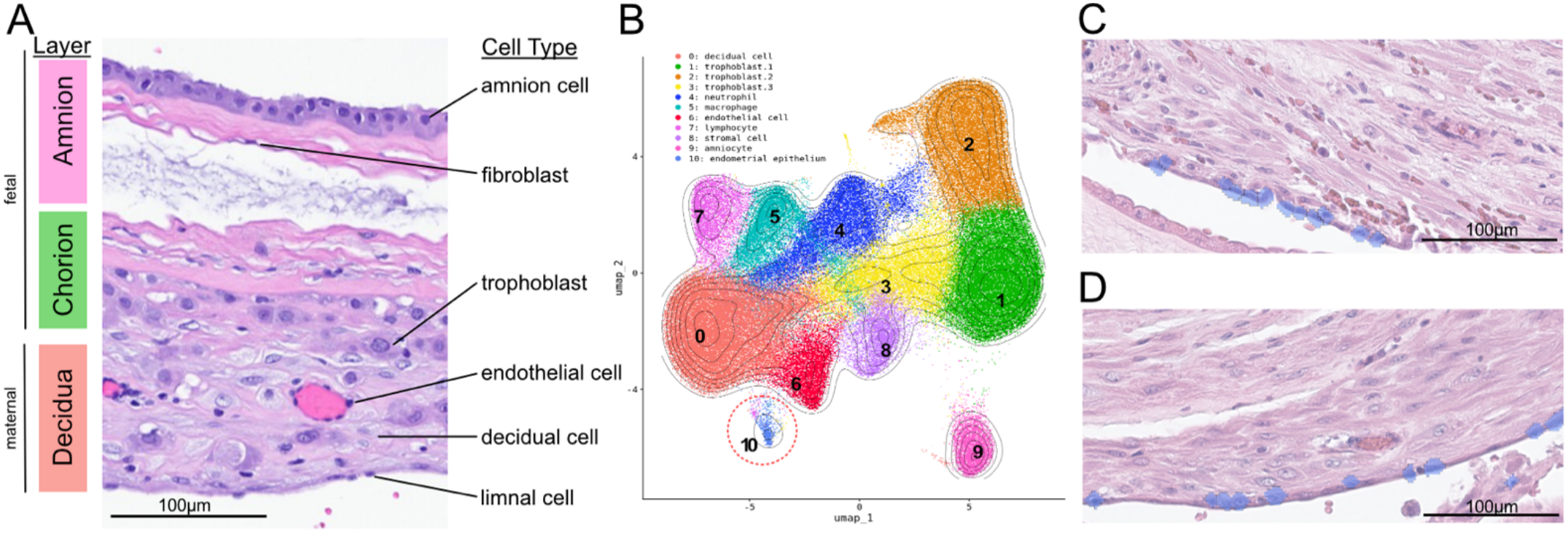
Identification of limnal cells. The placental membranes are comprised of three layers, the fetal-derived amnion and chorion and the maternally derived decidua (**A**). Examination of a spatial transcriptomic cluster with endometrial epithelial differentiation (**B**, UMAP plot, red dotted circle) overlayed on the corresponding histology shows the presence of a distinct layer of cells that outline the basal decidua (**C-D**, blue cells).

### Limnal cells show a distinct transcriptome

Due to the low read-depth of spatial transcriptomic data, we turned our attention to recent single cell studies. Limnal cell clusters were inferred in an SC dataset of the placental membrane in the 3^rd^ trimester.^32^ This was integrated with and compared to endometrial glandular epithelial cells from 1^st^ trimester placental disc (**Figure 2, Supplementary Table 2**).^28^ Consistent with the extensive physiologic transformation across pregnancy, we identified numerous DEG between endometrial epithelial cells in the 1^st^ and 3^rd^ trimesters. Using gene Ontology (GO) terms Glandular cells in the 3^rd^ trimester showed a preponderance of gene products present at sites responsible for cell shape and adhesion (**Figure 2**).

**Figure 2.**
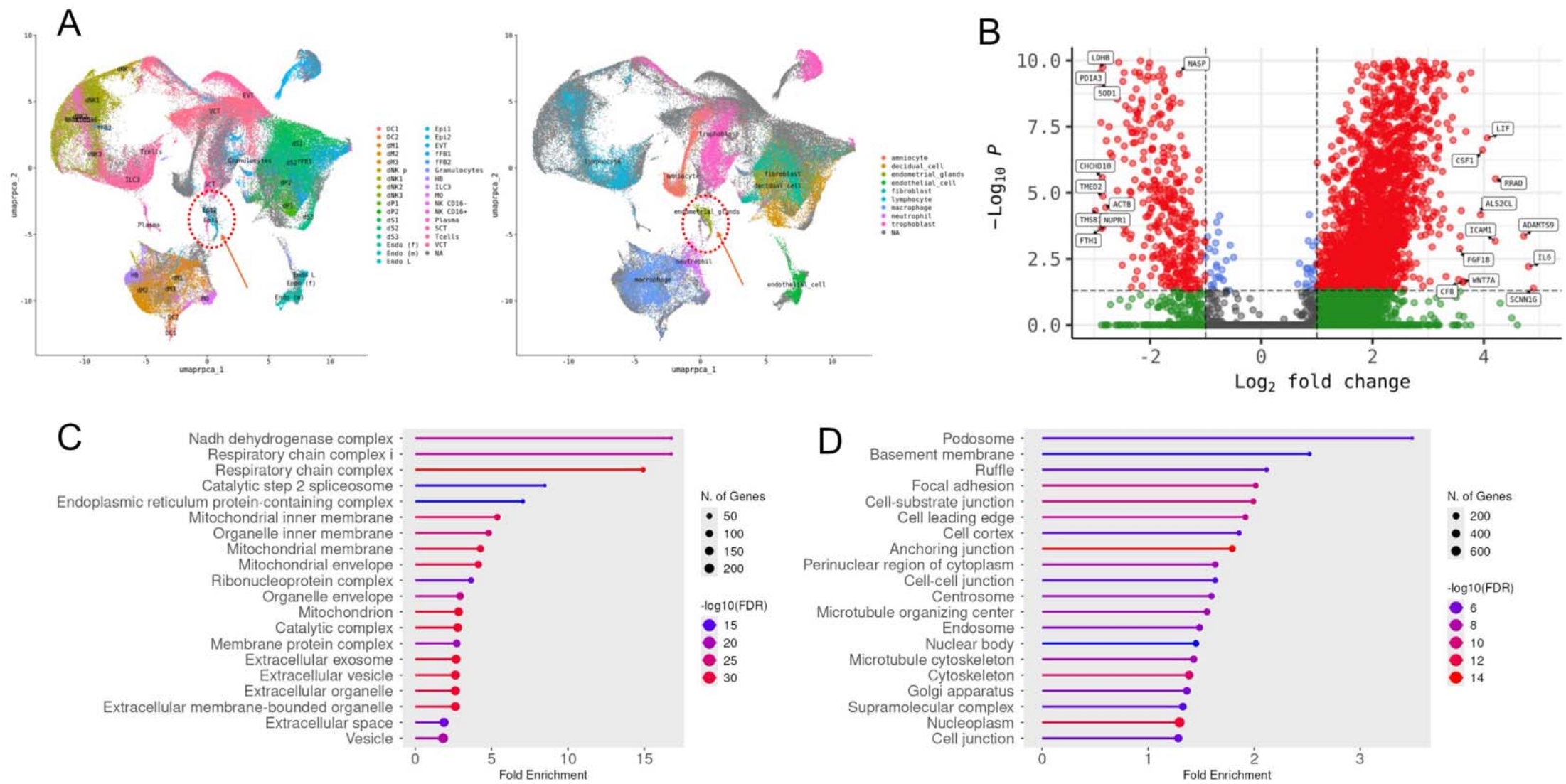
Functional change in endometrial glandular cells between the 1^st^ and 3^rd^ trimesters. Single cell sequencing data from 1^st^ trimester fetal-maternal interface (**A**, left) and 3^rd^ trimester placental membranes (**A**, right) were aligned, with endometrial glandular epithelial cells showing significant overlap in uniform manifold space. Transcriptional findings of the glandular cell types were compared. (**B**) There were numerous DEGs between 1^st^ trimester and 3^rd^ trimester glandular cells (left and right of volcano plot, respectively, Log_2_FC>|1|, p<0.05). Gene ontology (GO) term enrichment showed genes upregulated in 1^st^ trimester glandular cells localize to structures involving ATP production and protein synthesis (**C**, GO Cellular Component, FDR<0.05). Upregulated DEGs in the 3^rd^ trimester glandular cells are associated with structures involved in cell shape and adhesion (**D**, GO Cellular Component, FDR<0.05.

### Limnal cells form a stratum at the basal aspect of the membranes and may define the separation zone *in utero*

We performed conventional histology and IHC on placental membrane sections (**Figure 3A-B**). H&E staining identifies a population of cells with small, flattened nuclei and wispy to inapparent cytoplasm that outline the basal aspect of the decidua. IHC stains show that these cells express cytokeratin 8/18 (Cam5.2 clone) and PAX8 (**Figure 3C-D**), consistent with the DEGs identified by spatial transcriptomics.

**Figure 3.**
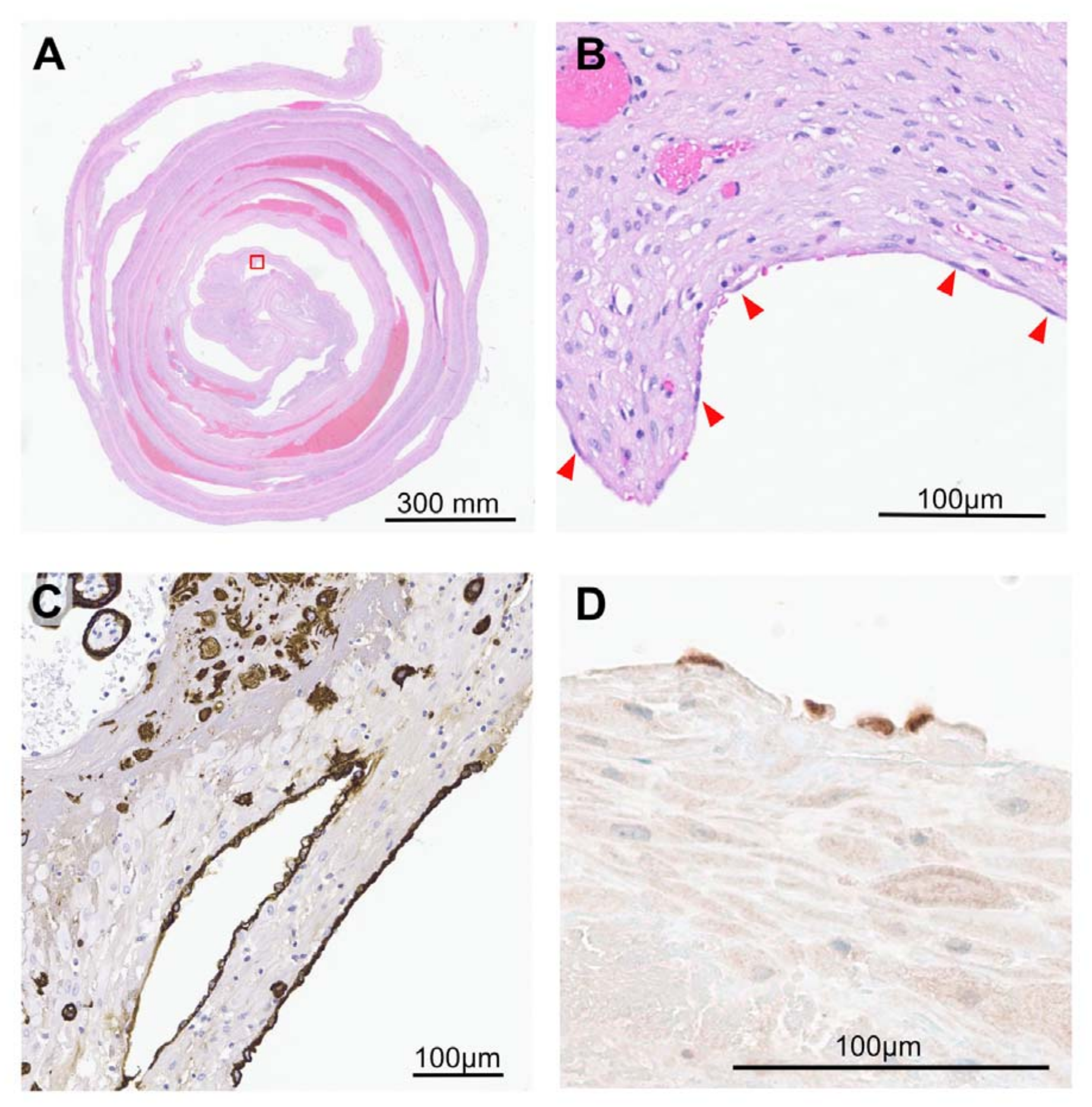
Identification of limnal cells by routine histology and immunohistochemistry. Membranes are traditionally prepared by forming spiraled rolls, then sectioned perpendicularly (**A**). At high magnification limnal cells may be seen highlighting the edge of the decidua, with flattened nuclei and thin to inapparent cytoplasm (**A**, red box, **B**, red arrows). Immunohistochemical staining shows that limnal cells are positive for cytokeratin 8/18 (Cam 5.2 clone, **C**) and PAX-8 (**D**).

During pregnancy, the membranes are attached to the uterine wall. Limnal cells, present at the basal aspect of the decidua, logically form a part of this attachment. To better understand this arrangement, we examined membranes from gravid hysterectomies – rare surgeries in which the uterus is removed with the placenta in place (**Figure 4**). (Images shown are from a case with placenta accreta spectrum, in which the disc is abnormally adherent. However, adherence is typically focal, related to scarring at the site of prior cesarean section, and membranes are rarely adherent if removal is attempted during delivery. Further, examination of cases in which hysterectomy was performed for non-accreta reasons shows similar findings). IHC staining identified a plexus of SLC34A2+ glands and CD34+ blood vessels within the deepest layer of the decidua (**Figure 4**). On higher power, glands within this plexus are lined by epithelial cells with flattened nuclei and wispy cytoplasm (**Figure 4B-C**), consistent with limnal cell morphology appreciated on placental membrane sections. From this, we infer that limnal cells are the upper halves of glands, pulled apart at membrane delivery.

**Figure 4.**
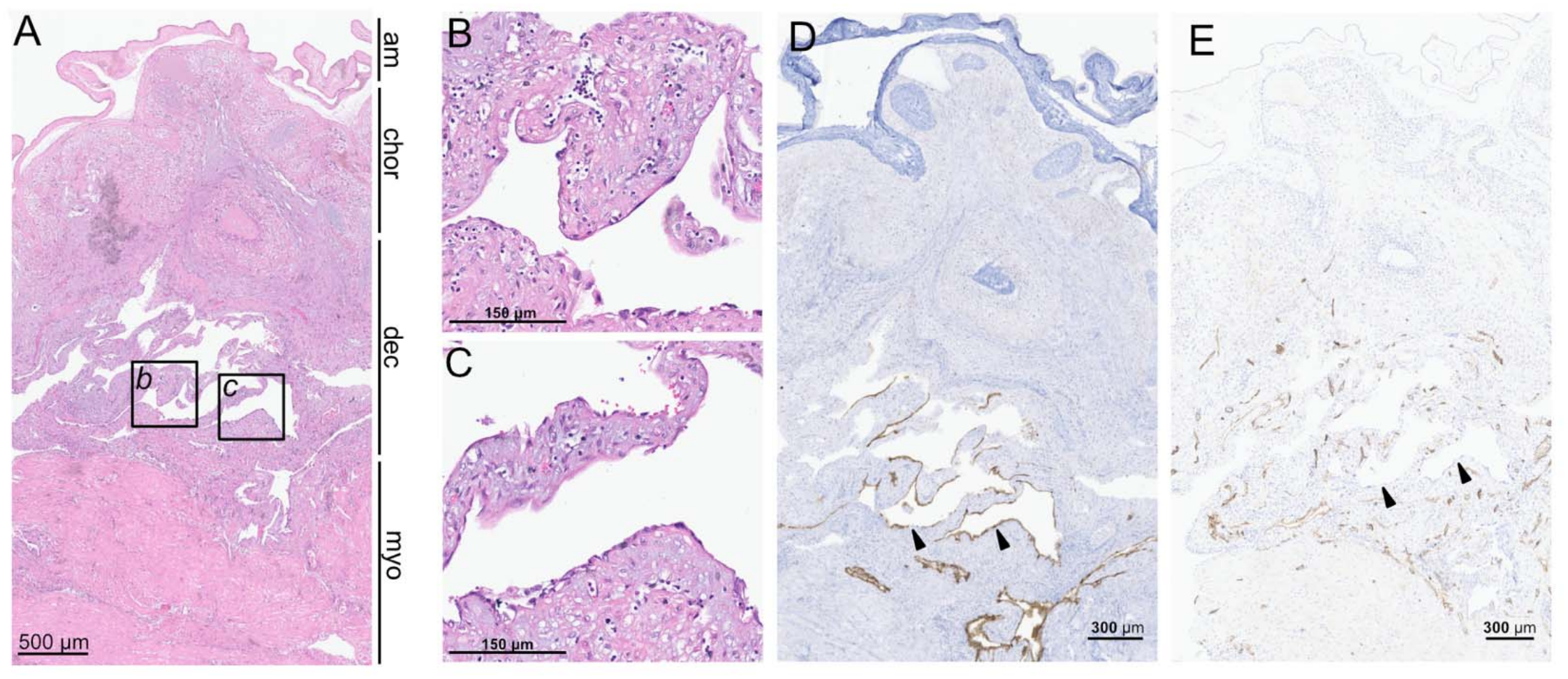
Morphology of limnal cells in utero. Low power H&E image (**A**) shows placental membranes attached to the underlying myometrium (am: amnion, chor: chorion, dec: decidua, myo: myometrium). A plexus of glands and blood vessels is appreciable immediately above the myometrium within the decidual layer, defining the proposed zone of separation. Higher magnification shows glandular lumens lined by limnal cells with flat, attenuated morphology (**B-C**). Glands stain positively for SLC34A2, a DEG highly expressed in limnal cells (**D**), while vessels show staining for CD34 staining, a vascular marker (**E**).

### The proportion of limned membrane varies, which is associated with clinical outcomes

Examination of membrane sections shows areas with limnal cells and areas of unlimned decidua (**Figure 5A** and **B, Supplementary Figures 2** and **3**). We performed patch classification across whole slides, showing that the basal membrane shows intermixed limned and unlimned areas (**Figure 5C, Supplementary Table 3**). To control for variability in tissue quantity, we defined proportion limned, which is the number of limned patches divided by the total number of limned and unlimned patches. We quantified proportion limned for a set of 2501 slides corresponding to 2344 cases (**Figure 5D**). Proportion limned was 0.167 ± 0.084. We tested whether this variation correlated with clinically significant outcomes using linear and logistic regression (**Table 2**). Decreased proportion limned was associated with higher EBL, larger hemoglobin drop, retroplacental hematoma, retained placenta, and fragmented placenta.

**Figure 5.**
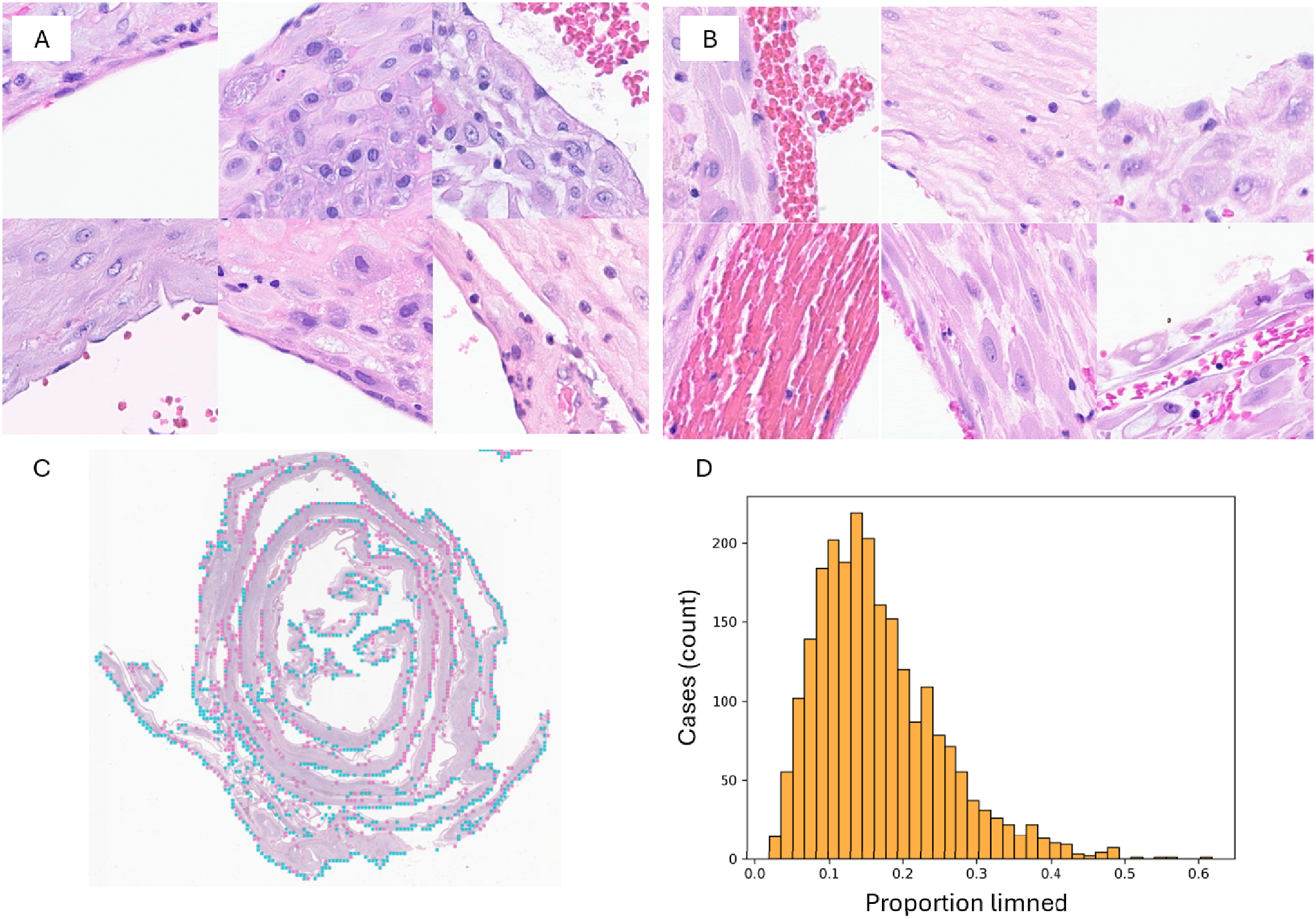
Membranes show variation of limned and unlimned area. We performed image classification of placental membrane patches. The basal aspect of the membranes showed a mixture of limned (**A**, 20x magnification) and unlimned (**B**) areas. Performing classification across a whole slide, we show these limned and unlimned areas are intermingled, with occasional long stretches (**C**, pink: limned, teal: unlimned, non-highlighted areas were classified as glass or other tissue types). Slides include variable amounts of tissue, so we calculated the proportion limned – the number of limned patches divided by the total of limned and unlimned patches. Proportion limned showed significant variability within our dataset (**D**).

### Literature search

Based on the reviewed literature, no prior reports were identified with features corresponding to limnal cells.

## DISCUSSION

### The miracle of afterbirth

Few vascularized tissues are regularly shed from mammals. Shed tissues are typically small and the process is slow. Lay press cite weeks for shedding deciduous teeth.^33^ The umbilical cord stump takes 6+/-2 days.^34^ Menstruation would seem to be a close analogue, but is preceded by several days of dropoff in circulating estrogen and progesterone.^35^ It should be emphasized that menstruation is driven by apoptosis and hemorrhage into the decidua, two features that are rare or pathological in the delivered placenta.^36^ Unassisted placental separation takes **6 minutes** (3-14 minutes 10-90^th^ percentile).^2^ Our findings support a novel model in which the plane of separation between the delivered membrane and residual decidua passes through lumen of modified, limned endometrial glands and decidual vessels, a supposition equally driven by the striking resemblance between the glandular-vascular plexus and perforations used in detachable paper (ticket stubs, notebooks, toilet paper, etc.).

Placental morphology is quite divergent across mammals, but glandular epithelium is frequently present at the interface. The canine placenta contains the a named glandular layer, while in mice and guinea pigs, an inverted fetal vitelline membrane apposes the endometrial lumen, forming an epithelial-to-epithelial interface.^37,38^ A final mammalian comparator is the cotton rat, *Sigmodon hispidus*, which can shed the epidermis and superficial dermis of its tail when trapped by a predator, then regrow it.^39,40^ This adaptation appears to be driven by a thin layer of glandular cells not present in the Norway rat tail.^39^

We measured a significant association between the proportion of limned basal decidua and adverse obstetric outcomes, suggesting a role in appropriate placenta separation. However, limned basal decidua of the placental membranes only tell half the story, as examination of membranes *in situ* show an extensive stratum having attenuated epithelial and angiomatous structures. The exact physical mechanics of separation have never been observed. Thus, it is not clear that the presence of unlimned basal decidua in membranes is simply due to decreased numbers of glands *in utero*. In studies of toilet paper, appropriate separation occurs along the line of perforations, while separation failure involves tears into the sheet.^41^ By analogy, unlimned areas could represent areas of separation failure in the membranes. Differences in the proportion of limned decidua would therefore relate to changes in the biomechanical properties of the glands and vessels. Further characterization of these structures in the placental separation zone is necessary.

### Evidence of distinctness

Every human cell is the differentiated form of the totipotent stem cells that comprise the morula. However, cell class is a useful construct for understanding the origins and probable behaviors of cells. That is, a cell with high expression of myeloperoxidase is very unlikely to have a rearranged T-cell receptor. In recent works, the requirements to describe a distinct cell type are 1. demonstration of distinct gene or protein expression; 2. distinct location or morphology; and 3. distinct function.^42–44^ For example, decidual stromal cells are endometrial cells transformed by long exposure to progesterone, with a distinct transcriptome, morphology, placental location, and role in implantation. Ultimately, the question is a matter of definition. If one considers decidual stromal cells distinct from non-pregnant endometrial stromal cells, the same logic applies to limnal cells and endometrial epithelium. We posit that limnal cells 1. have a distinct gene expression compared to first trimester glandular epithelial cells, 2. are distinctly located in the separation zone of the gravid uterus, or basal edge of delivered placental membranes, with unique attenuated morphology, and 3. play a role in normal placental separation at delivery.

### Prior art

Endometrial glandular cells are frequently described in single-cell preparations of the endometrium, and identified in the maternal-fetal interface.^27,28,43,45–47^ The Human Endometrial Cell Atlas, which integrates single-cell, single-nuclei, and spatial transcriptomic datasets, identified SOX9+ stem-like endometrial epithelial cells in the basalis that likely regenerate glandular epithelium in the functionalis over the menstrual cycle.^47^ Moreover, the transcriptional profile of functionalis glands changes over phases of the menstrual cycle in preparation for implantation.^47^ In pregnancy, endometrial glandular cells can be identified in small quantity from SC preparations of the 3^rd^-trimester placental membranes,^27,45^ as well as from 1^st^-trimester placental disc,^28^ though their function in normal parturition has not been described. Rather, endometrial glandular cells have been analyzed in the context of endometrial pathologies in pregnancy, such as preeclampsia or accreta. Afshar *et al*. identify a cluster consistent endometrial glandular cells, which are reduced or absent in areas of adherent placenta in cases of accreta.^46^ This is unsurprising, as accreta shows decreases in all decidual cells in areas of placental adherence. Wang *et al*., identified a *POU5F1+LGR5+* population of endometrial epithelial cells early in gestation linked to preeclampsia.^43^

Abnormally adherent placenta is associated with basal plate myometrial fibers, though interaction with endometrial glands is not noted.^12^ In a small study, lower serum MUC16 (as CA-125) was described in association with postpartum hemorrhage and abnormally adherent placenta, but the secreting cell and anatomy were not identified.^48^

### They’ve been here the whole time

We present readers with a paradox. We claim to identify a previously unrecognized cell type that is ubiquitous and clearly visible on H&E staining, so could have been identified at any point in the last 150 years.^49^ Diligent search has not identified a prior report, however much of the oldest literature is undigitized and untranslated, so it is more precise to state that limnal cells are under-described within the modern literature. Extensive literature has been written about the decidua at term, but relatively little about the role of endometrial epithelium. Nelson et al. studied remnant endometrial glands within the basal plate at term, however they do not describe attenuated cells, and their photomicrographs are of plump glands.^50^ Attenuated glandular epithelial cells expressing MUC1 were described in the 3^rd^ trimester endometrium and placental membrane in 1986 and 1989, though their basal decidual location was missed.^51,52^ There are several normal endometrial epithelial structures described, including the decidua vera – an endometrial cavity uninvolved by gestational sac which is gradually obliterated in most cases.^14,53^ We think this is an unlikely explanation given the ubiquity of limnal cells and non-attenuated morphology of decidua vera epithelium.

Pathologist workflows are efficient and streamlined. A single slide of placental membranes contains >20 GB of information. The process of rendering a text report of a few KB necessitates extreme compression. Eye tracking studies show that, as pathology residents advance in training, they focus their whole slide review on a small number of highly diagnostic patches and ignore the rest.^54,55^ As limnal cells were not associated with any disease, there was no reason to notice them, and the more expert an observer was, the less reason they had to notice them. Indeed, spatial transcriptomics and immunohistochemistry were needed to make the initial distinction.

## CONCLUSION

We described decidua limnal cells as a distinct, un(der)studied population of endometrial epithelium with attenuated appearance, basal localization in delivered membranes, and a district transcriptional profile compared to early pregnancy endometrium. We define the placental separation zone as a plexus of limned glands and endothelial vessels in the decidua, and propose that limned glands have a role in appropriate separation. Lower proportions of limned decidua correlate with postpartum hemorrhage, hemoglobin drop, and abnormally adherent placenta.

## ACKNOWLEDGEMENTS

Spatial transcriptomics were performed with the Indiana University Center for Genomic Medicine. Immunohistochemistry and histology work was supported by the Northwestern University Pathology Core Facility and a Cancer Center Support Grant (NCI CA060553).

## DATA AVAILABILITY STATEMENT

Code and models are available from the corresponding author upon request. Due to medical center restrictions, we are unable to freely distribute WSI. Interested investigators may contact the corresponding author to initiate a data use agreement.

