## Supplementary Table 1 and 2 for "Decidual limnal cells are a ubiquitous un(der)recognized, endometrial epithelial-derived cell with a role in placental separation at delivery"

**SUPPLEMENTARY TABLES 1-2**

| **Measure, n=2344 unless stated** | **Value** | **Percentage** |
| --- | --- | --- |
| Maternal age (years, n=2343) | 32.4+/-5.3 |  |
| Primiparous (n=2339) | 1285 |  |
| **Maternal race** |  |  |
| Black or African American | 329 | 14 |
| White | 1250 | 53 |
| Multiple | 420 | 18 |
| Others, unstated | 345 | 15 |
| Hispanic Ethnicity | 571 | 24 |
| Gestational age (weeks) | 37.1+/-4.5 |  |
| Diabetes in Pregnancy (any) | 262 | 11 |
| Hypertension in pregnancy (any) | 679 | 29 |
| Male fetal sex (n=2223) | 1119 | 50 |
| Birth weight (grams, n=2304) | 2876+/-847 |  |
| Birth weight z-score (n=2304) | -0.22+/-0.94 |  |
| Placenta small for gestational age (n=2166) | 816 | 38 |
| Maternal inflammatory response stage 2+ | 263 | 11 |
| Meconium-laden macrophages in membranes | 302 | 13 |

**Supplementary Table 1: Pregnancy characteristics of patients used for placental membrane patch classification and adverse outcomes**

|  | Pred amnion | Pred blood fibrin | Pred bp_limned | Pred bp_unlimned | Pred decidua | Pred decidual necrosis | Pred evt | Pred fib-evt | Pred fibrous | Pred glass | Pred mir_1 | Pred mir_2 | Pred mir_3 | Pred necrosis debris | Pred villi |
| --- | --- | --- | --- | --- | --- | --- | --- | --- | --- | --- | --- | --- | --- | --- | --- |
| amnion | 1721 | 2 | 8 | 10 | 0 | 1 | 2 | 1 | 8 | 2 | 1 | 1 | 10 | 0 | 6 |
| Blood fibrin | 1 | 3292 | 0 | 4 | 0 | 3 | 1 | 0 | 4 | 2 | 0 | 0 | 0 | 1 | 1 |
| bp_limned | 5 | 0 | 170 | 44 | 12 | 0 | 0 | 0 | 0 | 0 | 0 | 0 | 0 | 0 | 3 |
| bp_unlimned | 22 | 5 | 45 | 421 | 27 | 0 | 0 | 0 | 0 | 0 | 0 | 1 | 1 | 0 | 1 |
| decidua | 0 | 0 | 4 | 10 | 522 | 2 | 7 | 1 | 1 | 0 | 0 | 2 | 0 | 0 | 0 |
| Decidualn ecrosis | 0 | 4 | 0 | 2 | 1 | 273 | 1 | 0 | 7 | 0 | 0 | 1 | 0 | 2 | 0 |
| evt | 0 | 0 | 0 | 0 | 5 | 0 | 547 | 5 | 0 | 1 | 2 | 0 | 0 | 0 | 0 |
| Fib-evt | 5 | 0 | 2 | 1 | 1 | 0 | 8 | 170 | 0 | 0 | 13 | 1 | 0 | 0 | 0 |
| fibrous | 6 | 2 | 2 | 3 | 2 | 5 | 2 | 1 | 1178 | 1 | 0 | 22 | 3 | 2 | 0 |
| glass | 1 | 1 | 0 | 0 | 1 | 2 | 0 | 0 | 1 | 1331 | 0 | 0 | 0 | 0 | 0 |
| mir_1 | 3 | 0 | 0 | 0 | 1 | 0 | 12 | 8 | 2 | 0 | 134 | 5 | 1 | 1 | 0 |
| mir_2 | 11 | 1 | 0 | 0 | 8 | 1 | 0 | 0 | 14 | 0 | 7 | 151 | 6 | 3 | 0 |
| mir_3 | 12 | 0 | 0 | 0 | 0 | 0 | 0 | 0 | 0 | 1 | 1 | 5 | 116 | 5 | 1 |
| Necrosis debris | 0 | 2 | 0 | 1 | 0 | 0 | 0 | 0 | 1 | 0 | 0 | 1 | 7 | 202 | 0 |
| villi | 1 | 0 | 8 | 2 | 0 | 0 | 1 | 0 | 0 | 0 | 0 | 0 | 0 | 0 | 610 |

**Supplementary Table 2: Model performance in the validation set.**
